# MERS-CoV Seroprevalence in Humans in Ethiopia: A Cross-Sectional Study 2021–2024

**DOI:** 10.64898/2026.12.23.26371255

**Authors:** Johanna Wildemann, Minilu Dejene Yitna, Awgichew Terefe, Asaye Mitiku, Julia Tesch, Nicolas Heinemann, Andrea Sieberg-Riedel, John M. Drake, Michael L. Mann, Elisabeth Möncke-Buchner, Christian Drosten, Victor M. Corman, Lauren Carruth, Sally A. Lahm, Chirotaw Ayele Gizaw, Simenew Keskes Melaku, Amira A. Roess, Marcel A. Müller

## Abstract

Middle East respiratory syndrome coronavirus is endemic in dromedaries in Ethiopia with no official reports on camel-to-human transmissions. In a cross-sectional serological study, we sampled 405 humans from three different regions between 2021– 2024. We detected neutralizing activity against MERS-CoV in 4/405 (1%) samples coming from Afar and Oromia.

## Introduction

Zoonotic Middle East respiratory syndrome coronavirus (MERS-CoV) can cause severe respiratory disease in humans, comparable to COVID-19; however, it is not efficiently transmitted between humans (1). Dromedary camels serve as the primary source of human MERS-CoV outbreaks (2). Since 2012, MERS-CoV has caused nosocomial outbreaks, resulting in >2,600 human infections and >900 deaths, mainly on the Arabian Peninsula (2). Although MERS-CoV is endemic in African dromedaries (seropositivity >80%), human infections appear rare and predominantly subclinical (3-5). Human MERS-CoV infections in Ethiopia, home to an estimated 1.3 million camels (6), have not been documented.

### The study

Between August 2021 and February 2024, we collected 405 human serum samples in five samplings across the Afar, Somali, and Oromia regions in a household study in Ethiopia (ethical clearance: MoSHE/RD/141/875/19, details in **Annex**). In this cross-sectional study, independent participants were randomly recruited from different households in neighboring settlements and villages at each sampling time point. Among the participants, 232/405 (57.3%) were male, and 173/405 (42.7%) were female. Age information was available for 356 individuals, with a median age of 34 years (range: 18–80). Nasopharyngeal swabs were available for 360/405 (88.8%) individuals.

All 360 nasopharyngeal swabs were tested negative by an established MERS-CoV reverse transcription-quantitative PCR (RT-qPCR) targeting the region upstream of the envelope (E) gene (7). The 405 serum samples were screened using a recombinant histidine (His)-tagged S1 protein-based ELISA (rS1-ELISA, EUROIMMUN AG). Samples were diluted 1:101 and the rS1-ELISA cut-off optical density ratio (ODR) was set to 0.3 with a borderline region between 0.2−0.3 (1, 8). 54/72 samples with an ODR ≥0.2 with sufficient material were tested in a confirmatory plaque-reduction neutralization test (PRNT). According to a previously described algorithm (1, 4, 9), rS1-ELISA-reactive sera (ODR≥0.2, with 0.2–0.3 as borderline) were classified as stage I- and PRNT-confirmed sera were stage II-seropositive.

In the rS1-ELISA, we detected MERS-CoV S1 IgG reactivity in 36/405 (8.9%) individuals and an additional 36/405 (8.9%) with borderline reactivity (**Figure 1A, Annex Table 1**). The median ODR of 405 samples was 0.12 (range 0.03–1.92). In 4/5 samplings, MERS-CoV IgG positivity ranged between 2.0–6.25% which was comparable to previous findings from Kenya (2013 and 2022; **Figure 1B**) (4, 5). In the sampling from Afar in January 2023, 23/97 (23.7%) of samples were IgG-positive for MERS-CoV (**Figure 1A, B**). As this seroprevalence was unexpectedly high, we performed an in-depth investigation. The 97 samples originated from five locations in Afar: Diyelu, Gudube, Kella, Muzecamp, and Zemach. In Diyelu, 2/19 (11%) individuals and in Gudube 4/20 (20%) individuals showed anti-MERS-CoV rS1 reactivity. In Kella (0/8) and Zemach (0/18), no samples were rS1-ELISA-reactive (**Annex Figure 1**). In Muzecamp, 17/32 (53.1%) serum samples showed reactivity. Based on previous studies (10), we evaluated three potential causes of false-positive rS1-ELISA results: i) cross-reactive antibodies against SARS-CoV-2 spike protein (**Annex Figure 2**); ii) *Plasmodium falciparum* infection-associated antibodies against His-rich regions (11) (**Annex Figure 3**); and iii) non-specific antibodies resulting from virus-induced polyclonal B-cell activation (12) (**Annex Figure 4**). We assessed potential MERS-CoV cross-reactivity by SARS-CoV-2 antibodies by performing SARS-CoV-2 S1-based rELISA (EUROIMMUN) for the January 2023 sampling. A Spearman correlation analysis (n=97, r=-0.2498, p=0.0136) of rS1-ELISA ODRs of MERS-CoV and SARS-CoV-2 showed a weak negative correlation (**Annex Figure 2**). To assess putative cross-reactivity by *Plasmodium* infection-induced anti-His antibodies, we tested the same 97 samples with two in-house MERS-CoV rELISAs with His- and Fc-tagged MERS-CoV S1 proteins. The high correlation (r=0.8917, p<0.0001) (**Annex Figure 3**) argued against a pronounced anti-His-mediated reactivity. To exclude anti-MERS-CoV antibody cross-reactivity as a result of generalized polyclonal B-cell activation, we comparatively analyzed non-exhausted samples from January 2023 in four commercially available ELISAs for SARS-CoV-2 S1 (n=97), Mayaro virus antigen (n=95), Hepatitis B virus core antigen (HBc) (n=91), and Rift Valley Fever virus antigen (n=88). No generalized reactivity across assays was observed (**Annex Figure 4**), excluding polyclonal B-cell activation.

**Figure 1.**
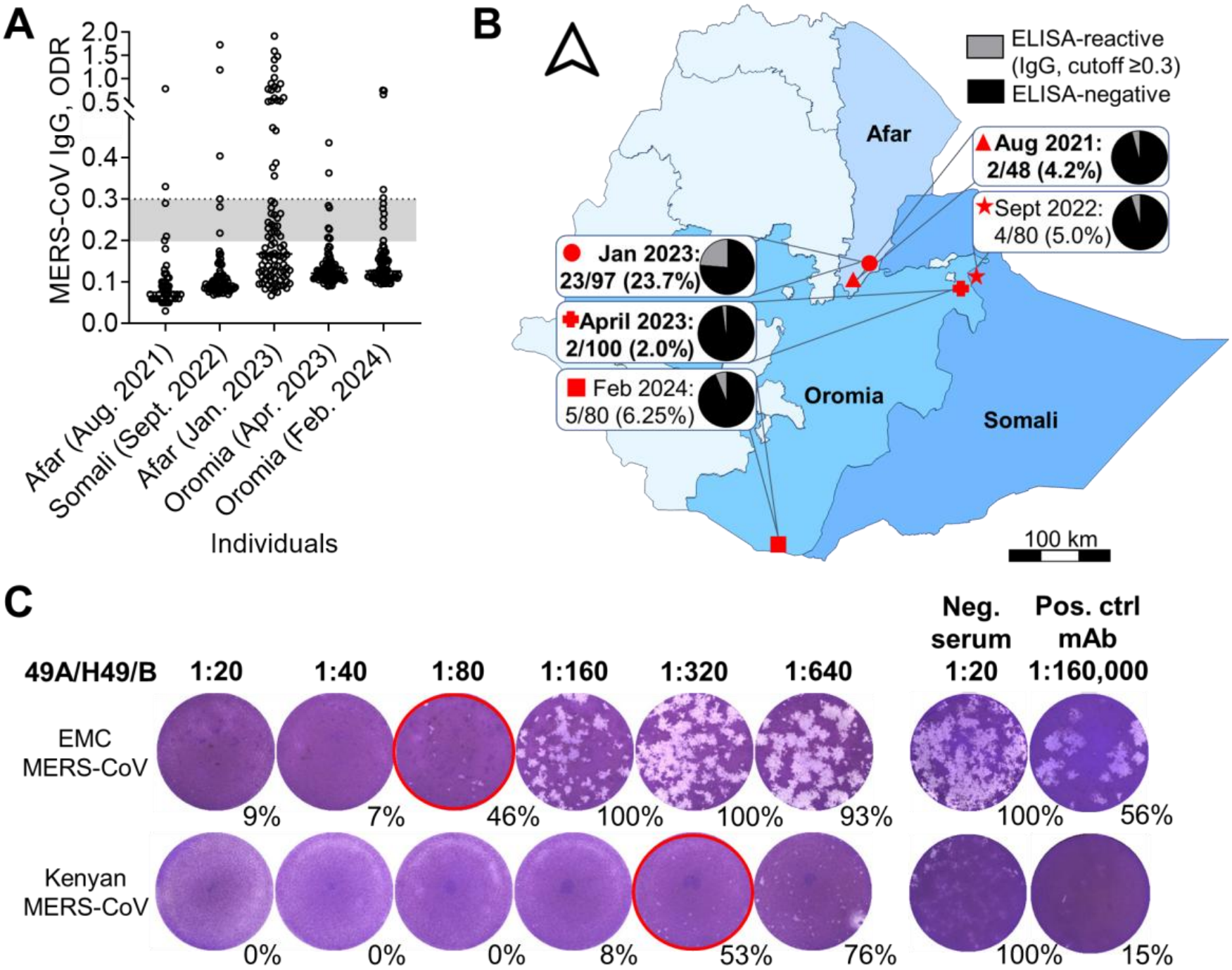
Cross-sectional MERS-CoV seroepidemiological study of humans in five samplings in three Ethiopian regions between 2021–2024. A) 36/405 individuals had anti-MERS-CoV IgGs, and 36 individuals were considered borderline by commercial MERS-CoV rS1-based IgG ELISA. Samples with neutralizing antibodies were highlighted as triangles. ODR ≥0.3 = rS1-ELISA-reactive (dashed line); ODR 0.2–0.3 = borderline (grey area) B) Geographic distribution of rS1-ELISA-reactive samples. Sampling sites where neutralizing antibodies were detected are shown in bold C) MERS-CoV PRNT of a human sample from Afar, August 2021, diluted 1:20–1:640. PRNT_50_ values are circled in red at 1:80 for MERS-CoV (EMC strain) and 1:320 (Kenyan strain).

**Table 1.** List of human samples with neutralizing antibodies against Middle East respiratory syndrome coronavirus from different sampling events in Ethiopia, 2021–2024.

| **Sample ID** | **Region, village** | **Sampling date** | **MERS-CoV rS1-ELISA IgG ODR** | **PRNT<sub>50</sub> *rEMC*** | **PRNT<sub>50</sub> *9954*** |
|---|---|---|---|---|---|
| 49/A/H49/B | Afar, Amibara | Aug. 2021 | 0.78 | 1:80 | 1:320 |
| 46/A/H1/B | Afar, Muzecamp | Jan. 2023 | 0.59 | negative | 1:20 |
| 56/A/H1/B | Afar, Muzecamp | Jan. 2023 | 0.47 | negative | 1:20 |
| 56/O/H1/B | Oromia, Boshuso | Apr. 2023 | 0.28 | negative | 1:20 |

ODR: OD ratio; PRNT: plaque-reduction neutralization test; rEMC: recombinant EMC MERS-CoV strain; 9954: L00009954 Kenyan MERS-CoV strain clade C2.2 (4).

For confirmation, all 36/36 MERS-CoV ELISA-reactive samples (**Annex Table 1**) and 18/36 borderline-reactive samples with sufficient material were analyzed by a specific MERS-CoV PRNT (8). We applied the prototypic MERS-CoV EMC (clade A) and, in parallel, a MERS-CoV isolate from a Kenyan camel (clade C) to incorporate an East African MERS-CoV lineage (4). One of the 54 tested individuals had PRNT_50_ titers of 1:80 (EMC) and 1:320 (Kenyan strain) (**Figure 1C**).

Additionally, 3/54 individuals had a PRNT_50_ titer of 1:20 for the Kenyan MERS-CoV strain (**Table 1, Annex Figure 5**). Of the four individuals with neutralizing antibodies, three were from Afar (two from Muzecamp), and one from Oromia (**Table 1**). The individuals from Afar had ODRs >0.3 (0.78, 0.59, 0.47) in the rS1-ELISA, while the individual from Oromia showed an ODR of 0.28.

## Conclusion

We present a cross-sectional serological MERS-CoV study in humans in Ethiopia. We provide serologic evidence of past human MERS-CoV infections in 4/405 (1%) individuals with neutralizing antibodies against MERS-CoV clade C. This is slightly higher than reported in a seroepidemiological study on livestock handlers in Kenya (0.18%) and a nationwide cross-sectional study performed in the Kingdom of Saudi Arabia (0.2%) (8, 9).

To date, Ethiopia has not officially reported any human MERS cases despite MERS-CoV endemicity in local dromedary camels. We hypothesize that several factors might explain the apparent absence of human MERS-CoV infections. First, cases may remain undiagnosed due to constrained diagnostic capacities, disease surveillance, and healthcare resources, a situation exacerbated by ongoing conflicts, internal displacement, and limited financial resources in the country. Second, local anthropogenic, social, demographic, and environmental factors, such as camel herding practices, comorbidities, or seasonal MERS-CoV incidence (4) may differ between Ethiopia and the Arabian Peninsula, potentially influencing infections or symptom patterns. Third, increased fitness of Arabian clade B lineage 5 (13) and reduced replication of Ethiopian clade C spike recombinants (14) may contribute to fewer symptomatic infections in Africa. These genotype differences may potentially influence virulence, transmission, and virus neutralization efficiency (4, 14). The latter is consistent with our finding that three sera neutralized Kenyan clade C virus but not EMC (clade A) with a PRNT_50_ titer of 1:20 (**Annex Figure 5**).

In the January 2023 sub-sampling, we observed an rS1-ELISA seropositivity of 23.7% (23/97), with Muzecamp having a seroprevalence of 53.1% (17/32), although this finding should be interpreted cautiously given the limited sample size and lack of exposure history. We excluded cross-reactivity due to high-titer anti-SARS-CoV-2 antibodies, anti-His antibodies, or pan-viral antibodies arising from virus-induced polyclonal B-cell activation. Although false positivity cannot be completely ruled out, the observed ELISA reactivity may reflect either non-specific serological responses or low-avidity or non-neutralizing antibodies observed in subclinical MERS-CoV infections (15). The two-staged testing algorithm ensures that only rELISA-reactive and borderline sera are tested by the labor-intensive PRNT analyses.

This study has several limitations. First, we had limited metadata and information on exposure history and lacked behavioral and clinical information for all individuals that could help determine the origin and infection history of detected cases and explain the high seroprevalence for the Muzecamp subset. Second, the sample size is small and follow-up data to monitor antibody responses over time were unavailable. Third, very few ELISA-reactive samples could be confirmed by PRNT. Future studies combining comprehensive sampling with molecular analyses are needed to clarify the epidemiological and phenotypic differences of MERS-CoV between East Africa and the Arabian Peninsula.

## Supporting information

Annex

## Data Availability

All data produced in the present study are available upon reasonable request to the authors.

## Acknowledgements

The authors thank all research team members for their support in sampling of human sera and nasopharyngeal swabs. We are grateful to all volunteers who consented to provide samples. We thank all people who participated in and supported the sampling in Ethiopia. A monoclonal antibody against MERS-CoV spike protein (mAb 7.7G6) was kindly provided by Berend-Jan Bosch (University of Utrecht, The Netherlands).

## Disclaimer

The authors have no conflict of interest. Authors M.A.M and V.M.C. are named on patents regarding SARS-CoV-2 serological testing and monoclonal antibodies.

