## Supplementary material for "MERS-CoV Seroprevalence in Humans in Ethiopia: A Cross-Sectional Study 2021–2024": Annex

[1]Charité – Universitätsmedizin Berlin, Berlin, Germany; [2]Addis Ababa Science and Technology University, Addis Ababa, Ethiopia; [3]Dilla University, Dilla, Ethiopia; [4]University of Georgia, Athens, Georgia, USA; [5]George Washington University, Washington, DC, USA; [6]German Center for Infection Research, Berlin, Germany; [7]Humboldt-Universität zu Berlin, Berlin, Germany; [8]Labor Berlin–Charité Vivantes GmbH, Berlin, Germany; [9]American University, Washington, DC, USA; [10]George Mason University, Fairfax, Virginia, USA; [11]Hawassa University, Hawassa, Ethiopia.


#### Material & Methods

##### Sampling sites

The sampling sites of this cross-sectional study were chosen based on information about traditional and emergent camel economies. However, data collection for this project was conducted during the COVID-19 pandemic and conflict between federal government military forces and regional armed groups and law enforcement in Ethiopia. As a result, we revised our data collection strategy to protect researchers’ and participants’ health, and to reflect shifting security conditions and political dynamics in Ethiopia. Therefore, study sites were selected based on results of reconnaissance trips by road to potential study areas of camel husbandry and trade in Ethiopia, combined with periodic updates on safety, climatic, and socio-ecological conditions provided by district and regional authorities and other local contacts in these regions. We also adjusted ongoing data collection processes and tools to accommodate changes in livestock policies and markets, patterns of population displacement and migration, and road blockages throughout the study period.

##### Sampling subjects

After obtaining informed consent, participants were seated in a comfortable position and venous blood samples of up to 5 mL were collected into Lithium Heparin Tubes and Clot Activator Tubes (BD Vacutainer®, UK) for subsequent analyses. Samples in Clot Activator Tubes were allowed to clot before centrifugation at 3,000 x g for 10 minutes to separate the serum. Additionally, nasopharyngeal swab samples were donated by 360/405 participants. Metadata, including participant age and sex were recorded on sampling forms at the time of collection. Furthermore, we obtained camel contact information and occupation information for a subset of samples. For n=153 participants camel contact information was recorded: there were 43 camel owners and 2 individuals consuming camel products. 108 persons indicated no camel contact or camel product consumption. Occupational data were available for n=95 participants, with the largest groups being farmers (n=16), merchants (n=13), and housewives (n=12).

All serum samples were aliquoted into pre-labelled 2 mL cryogenic vials in the field. Samples were preserved in a frozen state using dry shippers and transported to Addis Ababa Science and Technology University (AASTU), Addis Ababa, Ethiopia. To maintain consistent freezing conditions during storage at AASTU, dry shippers were utilized as a precaution against frequent power outages. The samples were subsequently transported in dry shippers to Charité – Universitätsmedizin Berlin. Upon arrival in Berlin, samples were immediately processed for analysis and afterwards stored at -80°C.

#### Enzyme-linked immunosorbent assays (ELISAs)

MERS-CoV-specific IgGs from human sera were detected by a commercial MERS-CoV recombinant Spike (S1-domain)-enzyme-linked immunosorbent assay (rS1-ELISA, EUROIMMUN AG, Germany) at a 1:101 dilution, as described previously (1-4). Samples with an ODR $\geq 0.3$ were considered ELISA-reactive, whereas samples with an ODR $\geq 0.2$ and $< 0.3$ were classified as borderline-reactive. ELISA-reactive and borderline-reactive sera with sufficient sample material were subsequently subjected to PRNT. Samples with confirmed neutralizing activity ($PRNT_{50}$ $\geq 1:20$) were classified as stage II-seropositive (4, 5). Due to limited sample volumes, the following tests were done with different total numbers of samples. SARS-CoV-2-specific IgGs from human sera (n=97) were detected by a commercial SARS-CoV-2 rS1 ELISA (EUROIMMUN AG, Germany) using a 1:101 dilution and an ODR $\geq 1.1$ as cut-off, according to manufacturer´s instruction. Mayaro virus-specific IgGs from human sera (n=95) were detected by a commercial Mayaro virus ELISA (EUROIMMUN AG, Germany) using a 1:101 dilution and an ODR $\geq 1.1$ as cut-off, according to manufacturer´s instruction. Hepatitis B virus anti-rHBc-specific IgGs from human sera (n=91) were detected by a commercial anti-rHBc (total) competition ELISA (DiaSorin Murex®, Italy) using a 1:2 dilution and an ODR $\leq 0.661$ as cut-off, according to manufacturer´s instruction. Rift Valley Fever virus-specific IgGs from human sera (n=88) were detected by a commercial Rift Valley Fever virus competition multi-species ELISA (ID.vet, France) using a 1:2 dilution and a competition percentage <40% as cut-off, according to manufacturer´s instruction.

For the His- and fc-tagged MERS-CoV S1 in-house ELISAs, 96-well plates were coated with 100 µL/well of 50 ng/well of commercially available his-S1 (#10737-CV-100, R&D Systems, USA) or fc-S1 (#REC31847-0.1MG, Be Scientific, UK) recombinant proteins, diluted in coating buffer (#163925, Bio-Rad, USA) over night. The plates were washed three times, samples were diluted 1:100 in sample buffer (EUROIMMUN AG, Germany), and 100 µL/well was applied onto the 96-well plate for 1 hour at 37°C. After three washing steps, 100 µL/well of enzyme-conjugate (EUROIMMUN AG, Germany) was applied for 1 hour at room temperature. The plate was washed three times and 100 µL/well of substrate (EUROIMMUN AG, Germany) was added for 15 minutes at room temperature. 100 µL stop solution (EUROIMMUN AG, Germany) was added and the plate was measured. The amount of coating-protein and serum dilution were titrated to determine the best conditions. The cut-offs were set based on previously analyzed sample sets from Kenya (n=18) and Germany (n=26). The cut-offs were set to the mean + 3x the standard deviation of the previously negative determined samples.

#### Cell culture

VeroB4 and VeroE6-TMPRSS2 (National Institute for Biological Standards and Control (NIBSC), 100978) were cultured in standard cell culture medium, which includes per 500 mL DMEM high glucose with L-Glutamine (Gibco, USA): 50 mL heat-inactivated fetal bovine serum (Gibco, USA), 5 mL 100 mM sodium pyruvate (Gibco, USA), 5 mL 100x Non-Essential Amino Acids Solution (Gibco, USA). Cells were incubated at 37°C and 5% $CO_2$ and split twice a week to 1:10–1:15. VeroE6-TMPRSS2 cells were cultured with 1 mg/mL Geneticin (G418, Gibco, USA) every second split, except for the experimental passage.

#### Viruses

Both MERS-CoV isolates have been isolated from respiratory samples, obtained from a Saudi Arabian patient (clade A EMC/2012) (6) and from a Kenyan camel (clade C2.2 Kenya No. L00009954) (1). High titer virus stocks were produced in VeroB4 (EMC) and VeroE6-TMPRSS2 (Kenyan virus) cells and were concentrated using Vivaspin columns (100,000 MWCO PES membrane; Sartorius). All virus stocks were quantified using plaque titration on VeroE6-TMPRSS2.

#### Plaque titration and plaque reduction neutralization test

VeroE6-TMPRSS2 cells ($3x10^5$ cells/mL, 0.25 ml volume) were seeded in 48-well plates in standard cell culture media one day prior to the experiment. Sera and controls were diluted (1:20) in DMEM (Gibco, USA) in 96-well plates. Serum-virus dilutions were mixed with DMEM to a total volume of 220 µL. We prepared a twofold serial dilution in 110 µL DMEM in a range of 1:20–1:640. 110 µL of twofold-concentrated recombinant MERS-CoV EMC/2012 (6) or of MERS-CoV clade C2.2 L00009954 (1) strain stock in DMEM were added to all wells to reach a final virus concentration of 35 plaque-forming units/well. The serum-virus mix was incubated at 37°C, 5% $CO_2$ for 1 hour. Media was removed from cells, and serum-virus dilutions were added onto the cell monolayer in duplicates. Plates were incubated for 1 hour at 37°C and 5% $CO_2$, inoculum was removed, and 250 µL/well Avicel (Sigma-Aldrich, USA) with 2x DMEM supplemented with 20% fetal calf serum, 2 mM sodium pyruvate, 2x Non-Essential Amino Acids Solution (250 µL/well) were added. Plates were incubated for 38 hours (EMC) or 52 hours (Kenyan virus), fixated with 6% paraformaldehyde for 30 minutes, and exported from the BSL-3 laboratory. Plates were stained with 1% crystal violet solution (Carl Roth, Germany).

A monoclonal antibody (mAb) against MERS-CoV Spike (mAb 7.7G6) served as a positive control in a dilution series of 1:80,000–1:2,560,000 (7). The PRNT titer was calculated based on a minimum 50% ($PRNT_{50}$) reduction in plaque counts. All positive results were confirmed in a second, independent PRNT. The average of two duplicates and two independent PRNTs was calculated to determine the $PRNT_{50}$ reduction. We determined the $PRNT_{50}$ within a fluctuation range between 45–55%.

#### Analysis

Graphing and statistical analysis was done using GraphPad prism version 9.5.1.

#### Ethics

Participants were informed that the study would involve screening for MERS-CoV and other viruses. They were also notified that samples would be transported to external laboratories for specialized diagnostic analysis. Consent forms were read aloud to participants in their local language to ensure comprehension. All study participants have given their written informed consent to participate in this research. Before the start of this study, we received ethical approval from the Ethiopian Ministry of Science and Higher Education (No.: MoSHE/RD/141/875/19) for human sampling. For analysis of human samples at Charité – Universitätsmedizin Berlin, Germany, we received an according ethical approval (EA1/026/19). For the study, we received ethical approval from the George Mason University – Office of Research Integrity and Assurance (OSP #120268). For shipment of human samples from Ethiopia to Germany, we had approval from the Ethiopian Food and Drug Authority (according to the Nagoya protocol).

#### Annex Figures

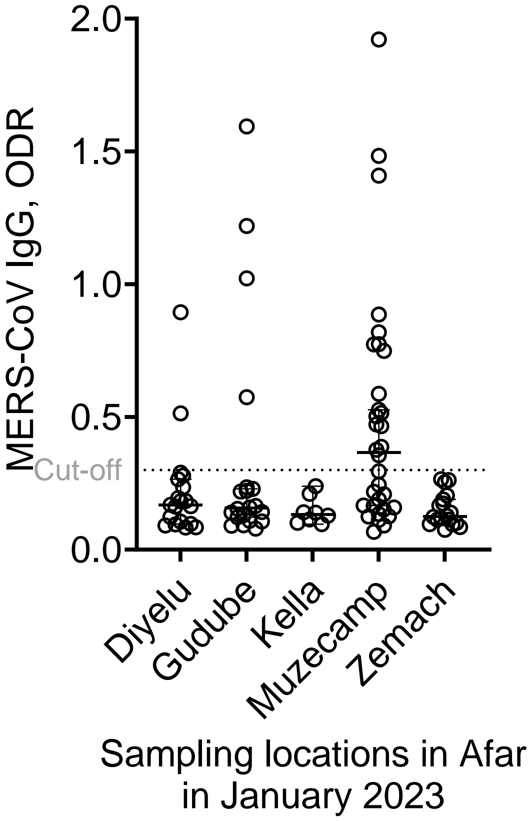


**Annex Figure 1: Results of the commercial MERS-CoV rS1-ELISA to detect IgG in n=97 human serum samples (diluted 1:101) from five locations in Afar region collected in January 2023.** Samples with ODR ≥0.3 (excluding borderline reactive sera ODR 0.2–0.3) were considered rS1-ELISA-reactive (dashed line), suggesting that 23/97 (23.7%) individuals of this sampling subset had MERS-CoV-reactive IgGs. Samples with neutralizing antibodies are highlighted as triangles. MERS-CoV: Middle East respiratory syndrome coronavirus; ODR: Optical density ratio.

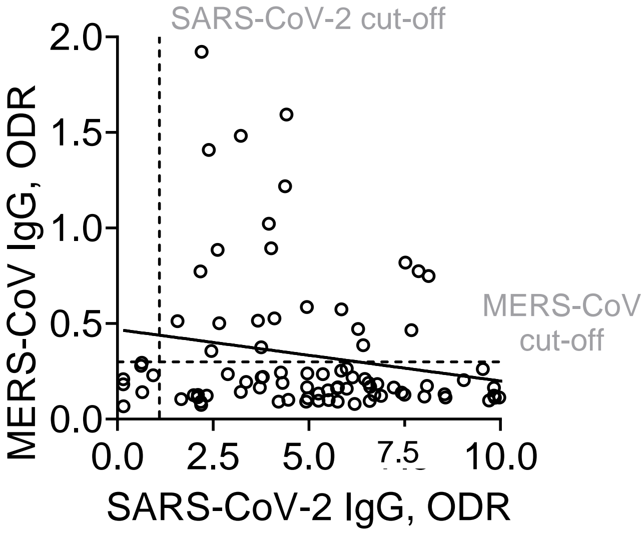


**Annex Figure 2: Antibody cross-reactivity analysis and correlation of SARS-CoV-2 and MERS-CoV rS1-ELISA ODRs of a subset sampling from Afar, January 2023.** The scatter plot depicts the association between SARS-CoV-2 rS1 IgG ELISA ODRs (x-axis) and MERS-CoV rS1 IgG ELISA ODRs (y-axis) in serum samples from Afar, January 2023 (n=97). The dashed lines indicate the cut-off thresholds for SARS-CoV-2 rS1-ELISA (ODR $\geq 1.1$, vertical line) and MERS-CoV rS1-ELISA (ODR $\geq 0.3$, horizontal line, excluding borderline reactive sera ODR 0.2–0.3). Data points are presented to evaluate the correlation between the two assays. The Spearman correlation coefficient ($r=-0.2498$, $p=0.0136$*) reveals a weak negative correlation, suggesting that antibody responses to SARS-CoV-2 and MERS-CoV are largely independent, ruling out significant cross-reactivity. Samples with neutralizing antibodies are highlighted as triangles. Samples in grey area were reactive in both ELISAs. MERS-CoV: Middle East respiratory syndrome Coronavirus; SARS-CoV-2: Severe acute respiratory syndrome coronavirus-2; ODR: Optical density ratio.

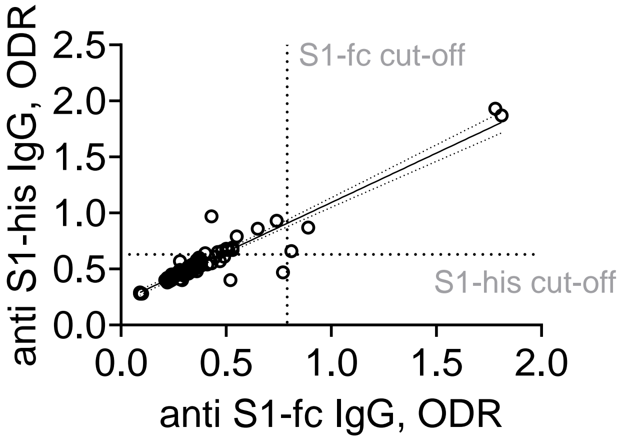


**Annex Figure 3: Antibody cross-reactivity analysis and correlation of ODRs of two MERS-CoV rELISAs, with His-tagged and fc-tagged MERS-CoV S1 protein, respectively.** The scatter plot depicts MERS-CoV rS1-fc ODRs (x-axis) and rS1-His ODRs (y-axis) in serum samples from Afar, January 2023 (n=97). The dashed lines indicate the cut-off thresholds for MERS-CoV rS1-fc ELISA (ODR $\geq 0.79$, vertical line) and rS1-His ELISA (ODR $\geq 0.63$, horizontal line). Data points are presented to evaluate the correlation between the two assays. The Spearman correlation coefficient ($r=0.8917$, $p<0.0001$****) reveals a strong association, suggesting that antibody responses to rS1-fc and rS1-His are largely dependent, ruling out significant cross-reactivity with *Plasmodium falciparum*-induced anti-His antibodies. Samples with neutralizing antibodies are highlighted as triangles. MERS-CoV: Middle East respiratory syndrome Coronavirus; ODR: Optical density ratio.

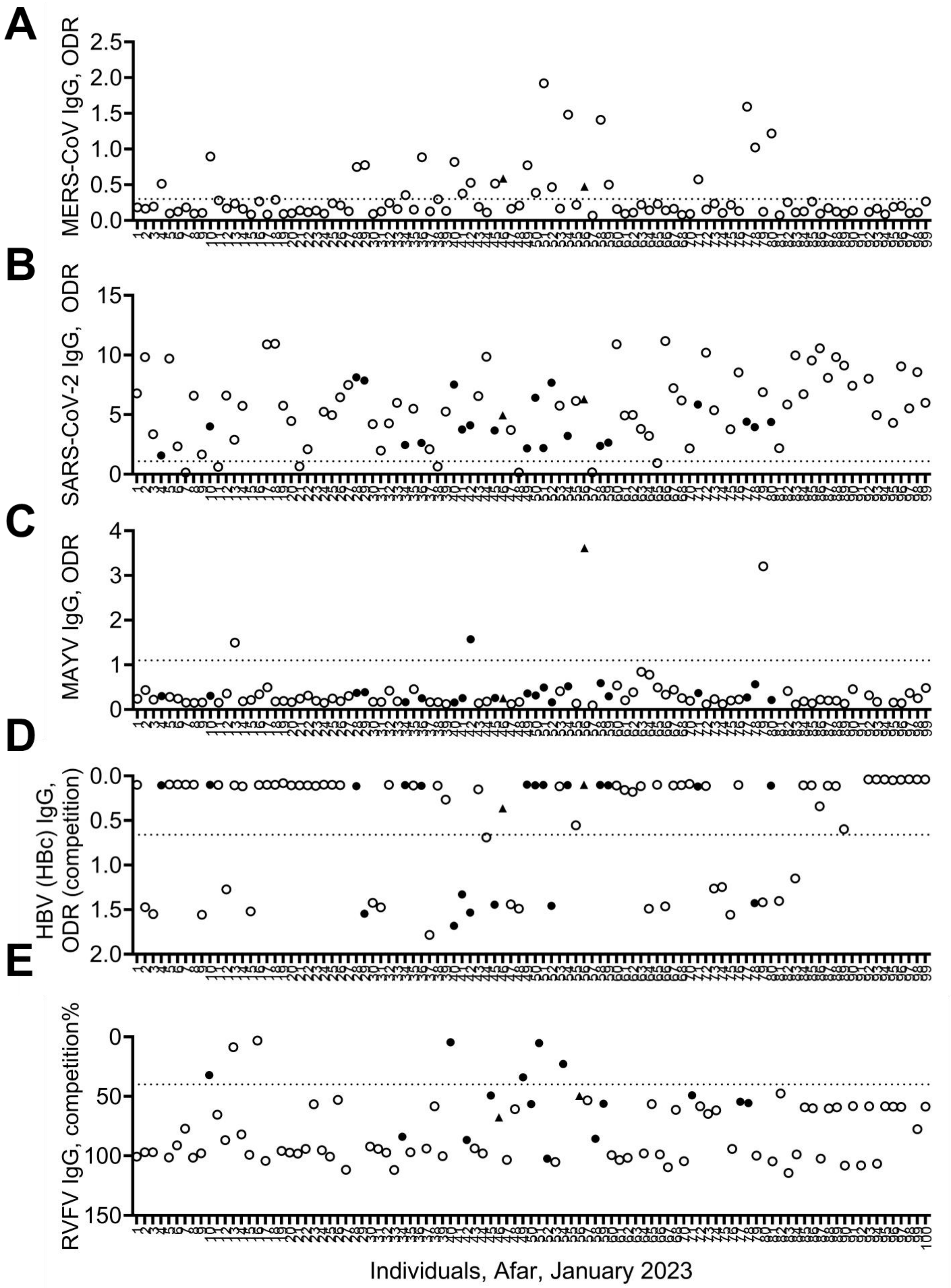

**Annex Figure 4: MERS-CoV, SARS-CoV-2, MAYV, HBV, RVFV IgG responses of individuals from Afar, 2023.** A) Results of commercial MERS-CoV rS1 ELISA to detect IgG responses. Samples with ODR ≥0.3 were considered rS1-ELISA-reactive (dashed line), excluding borderline reactive sera ODR 0.2–0.3, suggesting that 23/97 individuals had MERS-CoV-reactive IgGs. B) Results of commercial SARS-CoV-2 rS1-protein ELISA to detect IgG responses. Samples with ODR≥1.1 were considered rS1-ELISA-reactive (dashed line), suggesting that 90/97 individuals had SARS-CoV-2-reactive IgGs. C) Results of a commercial MAYV structural-protein ELISA to detect IgG responses. Samples with ODR≥1.1 were considered ELISA-reactive (dashed line), suggesting that 4/95 individuals had MAYV-reactive IgGs. D) Results of commercial HBV rHBc ELISA to detect IgG responses. Samples with ODR ≤0.661 were considered rHBc-ELISA-reactive (dashed line), suggesting that 65/91 individuals had HBV HBc-reactive IgGs. For consistency across all graphs, the y-axis for this competitive ELISA is inverted so that ELISA-reactive samples appear above the dashed threshold line. E) Results of commercial RVFV rN-protein ELISA to detect IgG responses. Samples ≤40% were considered rN-ELISA-reactive (dashed line), suggesting that 7/88 individuals had RVFV-reactive IgGs. For consistency across all graphs, the y-axis for this competitive ELISA is inverted so that ELISA-reactive samples appear above the dashed threshold line. B) – E) MERS-CoV reactive samples (ODR≥0.3, excluding borderline reactive sera) are highlighted as filled circles. Samples with MERS-CoV neutralizing antibodies are highlighted as triangles. MERS-CoV: Middle East respiratory syndrome coronavirus; SARS-CoV-2: Severe Acute respiratory syndrome coronavirus-2; MAYV: Mayaro virus; HBV: Hepatitis B virus; RVFV: Rift Valley fever virus; ODR: Optical density ratio

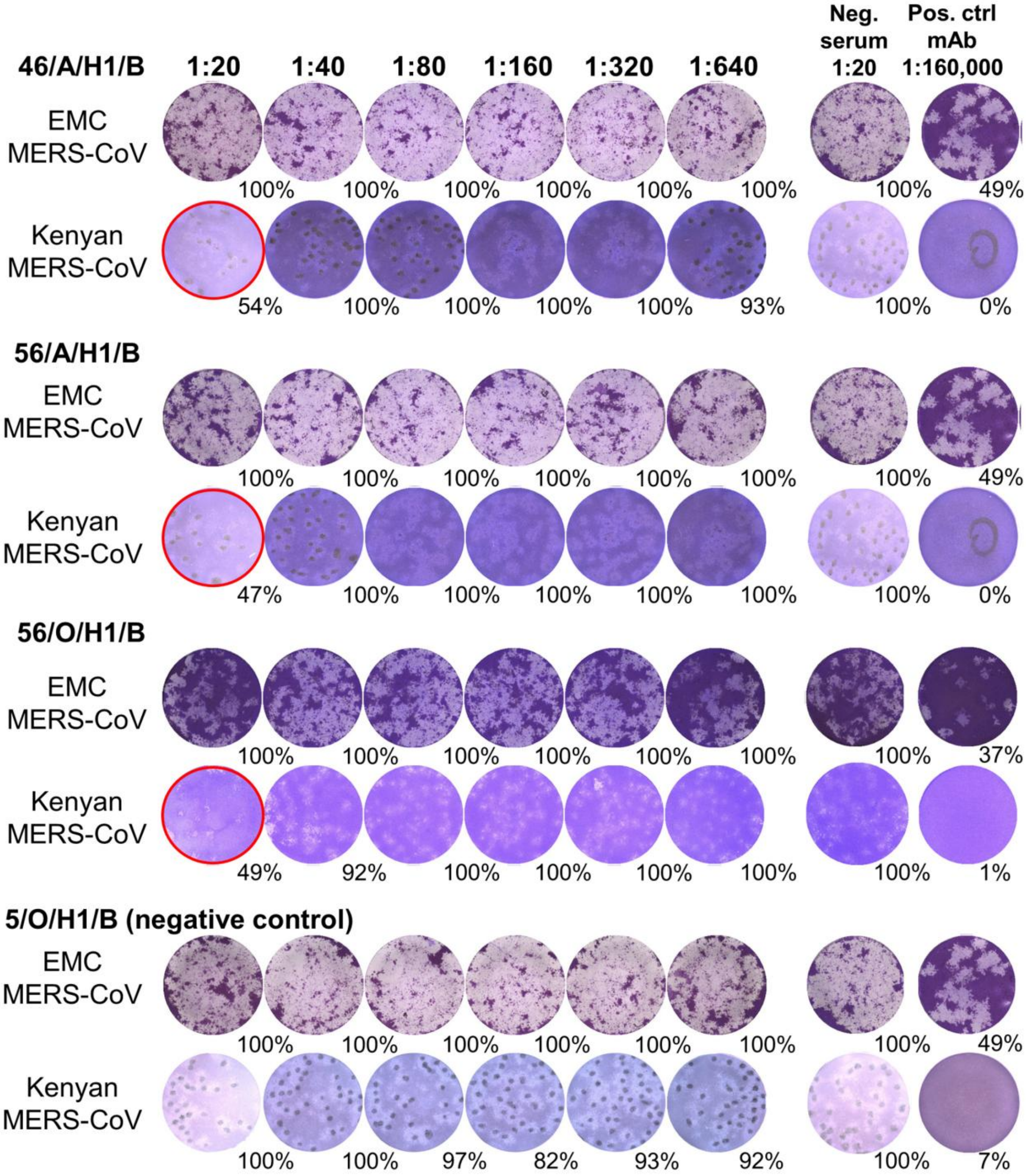


**Annex Figure 5: Representative MERS-CoV PRNTs of four human samples, tested with MERS-CoV rEMC and a Kenyan strain.** Samples are from Afar, Muzecamp (46/A/H1/B, 56/A/H1/B, 2023) and Oromia, Boshuso (56/O/H1/B, 2023) or Gendauseman (5/O/H1/B, 2023). The PRNT titer was calculated based on a minimum 50% ($PRNT_{50}$) reduction in plaque counts. For positive samples, values of the average of two duplicates and two independent PRNTs are shown. For the PRNT-negative control sample (5/O/H1/B), the average of two duplicates is shown. We determined the $PRNT_{50}$ within a fluctuation range between 45–55%. Samples were diluted 1:20–1:640. $PRNT_{50}$ values are circled in red.

### Annex Table

**Annex Table 1:** Middle East respiratory syndrome coronavirus EUROIMMUN AG rS1-ELISA reactive and borderline-reactive (ODR ≥0.2) human samples, sampled between 2021–24 in Ethiopia. Sample ID, sampling location, sampling date, MERS-CoV ODRs, and PRNT data are shown.

| Sample ID | Region, village | Sampling date | Occupation and/or camel contact | MERS-CoV rS1-ELISA (ODR) | $PRNT_{50}$ |
|---|---|---|---|---|---|
| 49/A/H49/B | Afar, Amibara | Aug. 2021 | n.d. | 0.78 | rEMC: 1:80; 9954: 1:320 |
| 51/A/H51/B | Afar, Amibara | Aug. 2021 | n.d. | 0.33 | negative |
| 57/A/H57/B | Afar, Amibara | Aug. 2021 | n.d. | 0.21 | negative |
| 77/A/H77/B | Afar, Amibara | Aug. 2021 | n.d. | 0.29 | negative |
| 98/A/H98/B | Afar, Amibara | Aug. 2021 | n.d. | 0.2 | negative |
| 2/S/H1/B | Somali, Gulhajo | Sep. 2022 | Camel milk consumption | 1.19 | negative |
| 13/S/H1/B | Somali, Gulhajo | Sep. 2022 | Camel owner | 0.3 | negative |
| 33/S/H1/B | Somali, Kubijarow | Sep. 2022 | n.d. | 0.22 | negative |
| 37/S/H1/B | Somali, Kubijarow | Sep. 2022 | House wife | 0.4 | negative |
| 44/S/H1/B | Somali, Fafen | Sep. 2022 | Camel milk consumption | 1.73 | negative |
| 64/S/H1/B | Somali, Kubijarow | Sep. 2022 | n.d. | 0.28 | negative |
| 4/A/H1/B | Afar, Diyelu | Jan. 2023 | Camel owner | 0.51 | negative |
| 10/A/H1/B | Afar, Diyelu | Jan. 2023 | n.d. | 0.89 | negative |
| 11/A/H1/B | Afar, Diyelu | Jan. 2023 | Camel owner | 0.28 | n.d. |
| 13/A/H1/B | Afar, Diyelu | Jan. 2023 | n.d. | 0.24 | n.d. |
| 16/A/H1/B | Afar, Diyelu | Jan. 2023 | n.d. | 0.27 | n.d. |

| | | | | | |
|---|---|---|---|---|---|
| 18/A/H1/B | Afar, Diyelu | Jan. 2023 | Camel owner | 0.29 | n.d. |
| 25/A/H1/B | Afar, Kella | Jan. 2023 | n.d. | 0.24 | n.d. |
| 26/A/H1/B | Afar, Kella | Jan. 2023 | Merchant | 0.21 | n.d. |
| 28/A/H1/B | Afar, Muzecamp | Jan. 2023 | n.d. | 0.75 | negative |
| 29/A/H1/B | Afar, Muzecamp | Jan. 2023 | n.d. | 0.77 | negative |
| 32/A/H1/B | Afar, Muzecamp | Jan. 2023 | n.d. | 0.24 | n.d. |
| 34/A/H1/B | Afar, Muzecamp | Jan. 2023 | n.d. | 0.36 | negative |
| 36/A/H1/B | Afar, Muzecamp | Jan. 2023 | n.d. | 0.89 | negative |
| 38/A/H1/B | Afar, Muzecamp | Jan. 2023 | n.d. | 0.29 | n.d. |
| 40/A/H1/B | Afar, Muzecamp | Jan. 2023 | n.d. | 0.82 | negative |
| 41/A/H1/B | Afar, Muzecamp | Jan. 2023 | n.d. | 0.38 | negative |
| 42/A/H1/B | Afar, Muzecamp | Jan. 2023 | n.d. | 0.53 | negative |
| 45/A/H1/B | Afar, Muzecamp | Jan. 2023 | n.d. | 0.52 | negative |
| 46/A/H1/B | Afar, Muzecamp | Jan. 2023 | n.d. | 0.59 | rEMC: negative; 9954: 1:20 |
| 48/A/H1/B | Afar, Muzecamp | Jan. 2023 | n.d. | 0.21 | n.d. |
| 49/A/H1/B | Afar, Muzecamp | Jan. 2023 | n.d. | 0.77 | negative |

| | | | | | |
|---|---|---|---|---|---|
| 50/A/H1/B | Afar, Muzecamp | Jan. 2023 | n.d. | 0.39 | negative |
| 51/A/H1/B | Afar, Muzecamp | Jan. 2023 | Merchant | 1.92 | negative |
| 52/A/H1/B | Afar, Muzecamp | Jan. 2023 | House wife | 0.47 | negative |
| 54/A/H1/B | Afar, Muzecamp | Jan. 2023 | n.d. | 1.48 | negative |
| 55/A/H1/B | Afar, Muzecamp | Jan. 2023 | n.d. | 0.22 | n.d. |
| 56/A/H1/B | Afar, Muzecamp | Jan. 2023 | n.d. | 0.47 | rEMC: negative; 9954: 1:20 |
| 58/A/H1/B | Afar, Muzecamp | Jan. 2023 | n.d. | 1.41 | negative |
| 59/A/H1/B | Afar, Muzecamp | Jan. 2023 | Student | 0.5 | negative |
| 63/A/H1/B | Afar, Gudube | Jan. 2023 | n.d. | 0.22 | n.d. |
| 65/A/H1/B | Afar, Gudube | Jan. 2023 | n.d. | 0.23 | n.d. |
| 71/A/H1/B | Afar, Gudube | Jan. 2023 | n.d. | 0.57 | negative |
| 73/A/H1/B | Afar, Gudube | Jan. 2023 | n.d. | 0.24 | n.d. |
| 75/A/H1/B | Afar, Gudube | Jan. 2023 | n.d. | 0.22 | n.d. |
| 77/A/H1/B | Afar, Gudube | Jan. 2023 | n.d. | 1.59 | negative |
| 78/A/H1/B | Afar, Gudube | Jan. 2023 | n.d. | 1.02 | negative |
| 80/A/H1/B | Afar, Gudube | Jan. 2023 | n.d. | 1.22 | negative |
| 82/A/H1/B | Afar, Zemach | Jan. 2023 | n.d. | 0.25 | n.d. |
| 85/A/H1/B | Afar, Zemach | Jan. 2023 | n.d. | 0.26 | n.d. |
| 96/A/H1/B | Afar, Zemach | Jan. 2023 | n.d. | 0.2 | n.d. |
| 99/A/H1/B | Afar, Zemach | Jan. 2023 | n.d. | 0.27 | n.d. |

| | | | | | |
|---|---|---|---|---|---|
| 5/O/H1/B | Oromia, Gendauseman | Apr. 2023 | Camel owner | 0.36 | negative |
| 9/O/H1/B | Oromia, Gendauseman | Apr. 2023 | Camel owner | 0.44 | negative |
| 31/O/H1/B | Oromia, Sodani | Apr. 2023 | n.d. | 0.21 | negative |
| 33/O/H1/B | Oromia, Sodani | Apr. 2023 | n.d. | 0.23 | negative |
| 40/O/H1/B | Oromia, Gende Abdi | Apr. 2023 | n.d. | 0.21 | negative |
| 48/O/H1/B | Oromia, Gende Abdi | Apr. 2023 | n.d. | 0.23 | negative |
| 49/O/H1/B | Oromia, Gende Abdi | Apr. 2023 | n.d. | 0.28 | negative |
| 56/O/H1/B | Oromia, Boshuso | Apr. 2023 | n.d. | 0.28 | rEMC: negative; 9954: 1:20 |
| 74/O/H1/B | Oromia, Boshuso | Apr. 2023 | n.d. | 0.21 | negative |
| 2/O/H1/B | Oromia, Legesure | Feb. 2024 | n.d. | 0.3 | negative |
| 3/O/H1/B | Oromia, Legesure | Feb. 2024 | n.d. | 0.27 | negative |
| 10/O/H1/B | Oromia, Legesure | Feb. 2024 | n.d. | 0.75 | negative |
| 27/O/H1/B | Oromia, kilil-5 | Feb. 2024 | n.d. | 0.74 | negative |
| 33/O/H1/B | Oromia, Lalabije | Feb. 2024 | n.d. | 0.65 | negative |
| 37/O/H1/B | Oromia, Lalabije | Feb. 2024 | n.d. | 0.25 | negative |
| 39/O/H1/B | Oromia, Lalabije | Feb. 2024 | n.d. | 0.29 | negative |

| | | | | | |
|---|---|---|---|---|---|
| 57/O/H1/B | Oromia, Lalabije | Feb. 2024 | n.d. | 0.2 | negative |
| 58/O/H1/B | Oromia, Lalabije | Feb. 2024 | n.d. | 0.32 | negative |
| 61/O/H1/B | Oromia, Lalabije | Feb. 2024 | n.d. | 0.28 | negative |
| 72/O/H1/B | Oromia, Lege sure | Feb. 2024 | n.d. | 0.23 | negative |

MERS-CoV: Middle East respiratory syndrome coronavirus; ODR: OD ratio; n.d.: not determined; rEMC: recombinant EMC MERS-CoV strain (6); 9954: L00009954 Kenyan MERS-CoV strain clade C2.2 (1).

### Annex References
